# Trends of hospitalizations and mortality by *Listeria monocytogenes* infections in Spain (2016-2024)

**DOI:** 10.64898/2026.11.28.26369178

**Authors:** Sandra Coronado-Fernandez, Isabel Mendo-Pedrajas, Pilar Rondon-Fernandez, Beatriz Valle-Borrego, Clara Peiro-Villalba, Rafael Garcia-Carretero

**Affiliations:** Department of Internal Medicine, Hospital Universitario Severo Ochoa (Madrid, Spain)

## Abstract

**Background:** Listeriosis is a foodborne infection associated with high mortality among vulnerable patients. This study aimed to describe the demographic and clinical characteristics, temporal trends, and geographical distribution of hospitalizations for *Listeria monocytogenes* infection in Spain between 2016 and 2024.

**Methods:** We conducted a nationwide retrospective observational study of hospitalizations for *L. monocytogenes* infection recorded in Spain between 2016 and 2024. Demographic characteristics, comorbidities, clinical manifestations, admission to intensive care units (ICUs), length of hospital stay, and in-hospital mortality were analyzed. Temporal trends and geographical distribution were described, including population-based hospitalization rates for each autonomous community.

**Results:** A total of 3,893 patients hospitalized with *L. monocytogenes* infection were included. The annual number of hospitalizations ranged from 333 in 2020 to 612 in 2019, with a progressive increase until 2019, a marked decline in 2020, and a subsequent recovery. Andalusia and Catalonia had the highest absolute numbers of hospitalizations, whereas population-based hospitalization rates were highest in Galicia, Andalusia, Madrid, and Aragon. The hospitalized population had a high burden of comorbidity, with hypertension (31%), solid malignancy (26%), type 2 diabetes mellitus (25%), and chronic kidney disease (17%) among the most frequent conditions. Eighteen percent of patients were admitted to an ICU. The main recorded clinical manifestations were pneumonia (39%), central nervous system involvement (30%), bacteremia (25%), and sepsis (13%); meningitis was the predominant neurological manifestation. Overall in-hospital mortality was 18%, with annual rates ranging from 14% to 22%.

**Conclusions:** Hospitalizations for *L. monocytogenes* infection in Spain were associated with a high burden of comorbidity, substantial clinical severity, and high mortality. Temporal trends peaked in 2019, followed by a decline in 2020 and a subsequent recovery. Geographical differences in hospitalization rates warrant a joint assessment of hospital discharge records and epidemiological and microbiological surveillance systems.

## 1. INTRODUCTION

*Listeria monocytogenes* infection is an uncommon foodborne disease that is of particular concern because of its potential to cause severe invasive disease and its associated high mortality [1, 2]. The disease primarily affects older adults, patients with underlying conditions or immunosuppression, and pregnant women. Its main invasive presentations include bacteremia, sepsis, and central nervous system infection, whereas infection during pregnancy may have serious consequences for the fetus and newborn, even when maternal illness is mild [2–4]. Control remains challenging because the microorganism can persist in the environment and throughout the food chain, including under refrigeration conditions, facilitating both sporadic cases and outbreaks [5, 6].

The importance of listeriosis as a public health problem is reflected in its recent trends in Europe. In 2023, a total of 2,952 confirmed cases of invasive listeriosis were reported in the European Union, the highest number since European-level surveillance began in 2007. That year, 1,497 hospitalizations and 335 deaths were reported, most of them among people aged over 65 years [7]. This pattern highlights the particular vulnerability of older adults and the importance of characterizing disease trends in the context of an ageing population and a high prevalence of chronic diseases [2**?**].

In Spain, studies based on hospital records have documented an increase in listeriosis over recent decades. Between 1997 and 2015, 5,696 hospitalizations were recorded, with an increasing trend and a greater burden among older adults [8]. Subsequently, a nationwide analysis of hospital discharge records for 2000–2021 confirmed an increase in hospitalization rates and in-hospital mortality [9]. This trend was marked by the 2019 outbreak in Andalusia, associated with the consumption of contaminated stuffed pork, which resulted in 207 confirmed cases and 141 hospitalizations [10]. Studies conducted in different Spanish regions have also described geographical variability and clusters of cases, underscoring the importance of analyzing the geographical distribution of the disease [11, 12].

Previous national studies have contributed to characterizing the epidemiology of listeriosis in Spain through analyses of hospital records and surveillance systems, identifying temporal trends and describing the general characteristics of cases [8, 9, 13]. However, these studies cover periods ending in 2021 or 2022. It is therefore necessary to extend the characterization of hospitalized patients to more recent years and assess temporal and geographical trends, including the period following the COVID-19 pandemic.

Accordingly, this study aimed to describe the temporal and geographical distribution and the clinical and demographic characteristics of patients hospitalized with *L. monocytogenes* infection in Spain between 2016 and 2024. We analyzed distributions by age and sex, comorbidities, clinical manifestations, admission to intensive care units, length of hospital stay, and in-hospital mortality.

## 2. MATERIALS AND METHODS

### A. Study design

We conducted a nationwide retrospective observational study using data from the Minimum Basic Data Set for Hospital Discharges (CMBD-H) of the Spanish Ministry of Health. Although we analyzed hospitalizations, we only included unique patients hospitalized with a diagnosis of *Listeria monocytogenes* infection in Spain between January 1, 2016, and December 31, 2024.

### B. Variable selection

Cases were identified using code A32 (listeriosis), recorded in any diagnostic position in the CMBD-H. Demographic variables (age and sex), year of admission, and autonomous community were collected. Comorbidities were identified from the diagnoses recorded in the database. The Charlson Comorbidity Index (CCI) modified by Quan et al. was calculated [14]. The clinical manifestations and complications assessed included bacteremia, sepsis, pneumonia, central nervous system involvement (including meningitis, encephalitis, and brain abscess), thrombosis, and acute gastroenteritis. Pregnancy-related cases and neonatal listeriosis were also identified. Admission to an intensive care unit (ICU), length of hospital stay, and in-hospital mortality were recorded. Comorbidities and clinical manifestations were identified using the corresponding diagnostic codes.

### C. Statistical analysis

Categorical variables were expressed as absolute frequencies and percentages, and quantitative variables as medians and interquartile ranges (IQRs). Hospitalization rates per 100,000 inhabitants were calculated overall and by year, age group, and autonomous community. Poisson regression models, with year treated as a continuous time variable, were used to assess temporal trends in hospitalizations and in-hospital mortality. A p value of less than 0.05 was considered statistically significant. Statistical analyses were performed using R, version 4.2.1.

## 3. RESULTS

A total of 3,893 patients hospitalized with a diagnosis of *Listeria monocytogenes* infection in Spain between 2016 and 2024 were included. The annual number of hospital admissions varied during the study period, ranging from 612 in 2019 to 333 in 2020. A Poisson regression model with a log link was fitted to examine the temporal trend of cases of listeriosis over the studied period. Hospitalized patients in 2019 showed a significant increase over the rest of the years, with Incidence Rate Ratio (IRR) of 1.59, 95% CI [1.42, 1.79], p<0.05. Increases were observed between 2016 and 2018, followed by a marked decline in 2020 (IRR=0.78, 95% CI [0.68, 0.90], p<0.05) and a subsequent recovery, with relatively stable figures between 2021 and 2024 (mean IRR=0,98, 95% CI [0.87, 1.12], p=0.34), with no statistical significance. The peak recorded in 2019, with 612 cases, coincided with the listeriosis outbreak in Andalusia, which resulted in more than 200 confirmed cases and 141 hospitalizations (Figure 1).

**Fig. 1.**
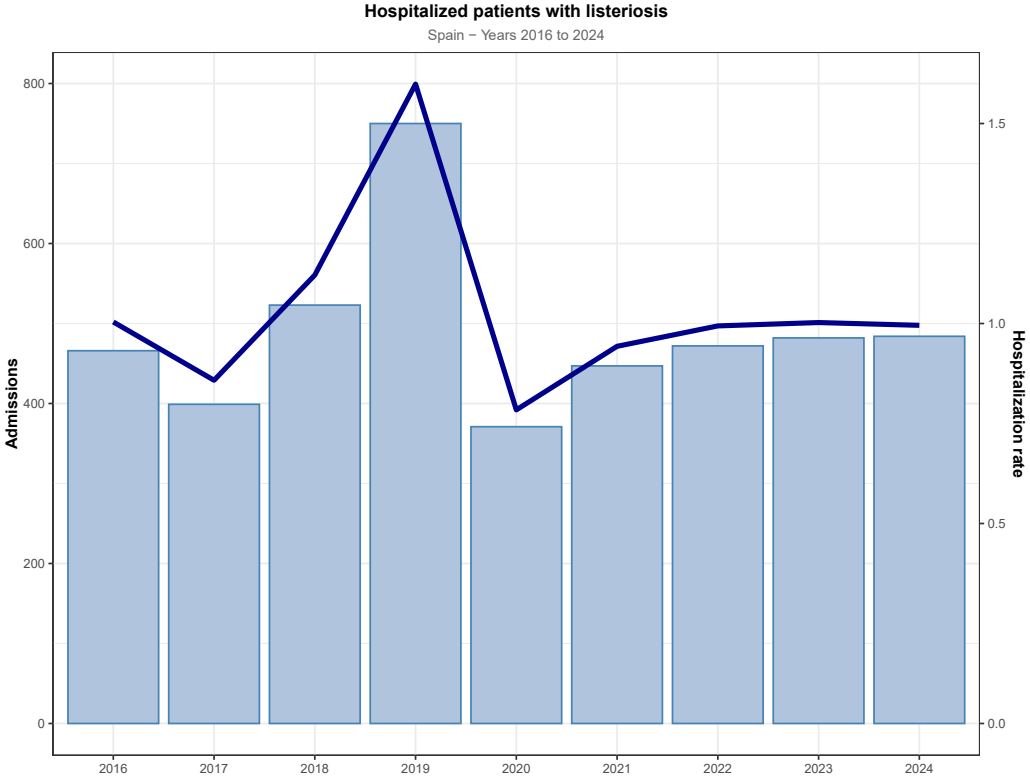
Temporal trend in Listeria infections in Spain (2016– 2024).

The distribution of hospital admissions varied across autonomous communities. In absolute terms, Andalusia and Catalonia accounted for the highest numbers of admissions, followed by Madrid. However, the pattern differed when population-based rates were considered, with the highest hospitalization rates observed in Galicia, Andalusia, Madrid, and Aragon (Figure 2).

**Fig. 2.**
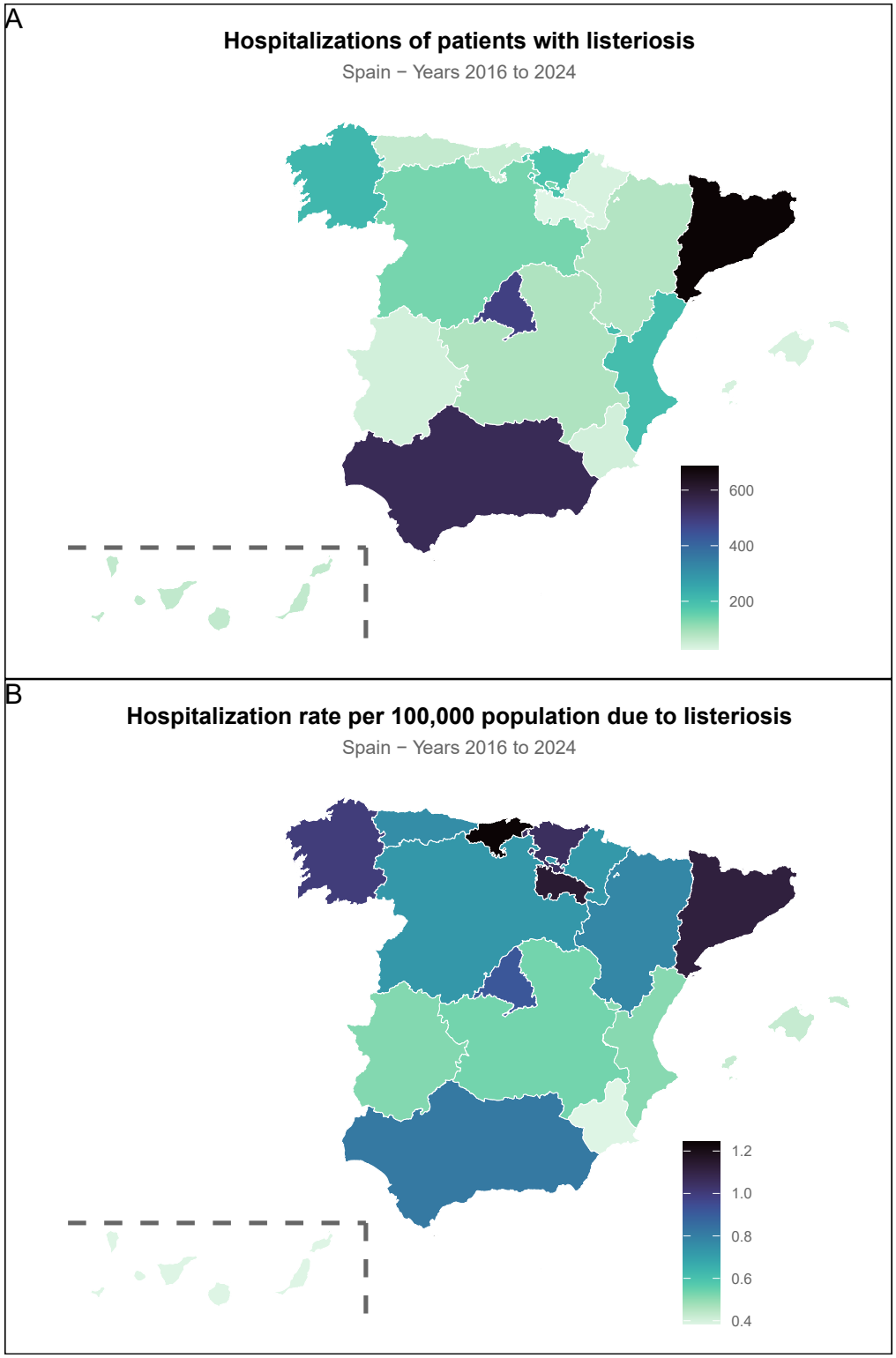
Geographical distribution of listeriosis in Spain (2016– 2024).

The burden of comorbidity was high. Hypertension was the most frequent comorbidity, present in 1,192 patients (31%), followed by solid malignancy in 1,003 (26%), type 2 diabetes mellitus in 955 (25%), chronic kidney disease in 643 (17%), and heart failure in 543 (14%). Coronary artery disease was also recorded in 363 patients (9.3%), chronic lung disease in 336 (8.6%), obesity in 270 (6.9%), cerebrovascular disease in 71 (1.8%), HIV infection in 48 (1.2%), and SARS-CoV-2 infection in 116 (3.0%). The median Charlson Comorbidity Index was 2 (interquartile range, 0–3); 23% of patients had a score of *≥*4 and 49% had a score of 2–3, indicating a substantial burden of comorbidity.

Admission to an intensive care unit was recorded for 690 patients (18%). The median length of hospital stay was 14 days (interquartile range, 8–23). Regarding clinical manifestations and complications, 974 episodes of bacteremia (25%), 524 of sepsis (13%), 1,515 of pneumonia (39%), and 40 of thrombosis (1.0%) were recorded. Central nervous system involvement was observed in 1,175 patients (30%) and manifested mainly as meningitis, diagnosed in 1,145 patients (29% of the total), whereas encephalitis and brain abscess were less frequent, with 53 (1.4%) and 30 cases (0.8%), respectively. Because some manifestations could coexist, the clinical categories were not necessarily mutually exclusive.

There were 37 pregnancy-related episodes (1.0%), 48 neonatal cases (1.2%), and 15 cases of acute gastroenteritis (0.4%). Overall, these findings show that the clinical presentation was dominated by invasive forms, particularly bacteremia, sepsis, pneumonia, and neurological involvement, whereas obstetric, neonatal, and gastrointestinal presentations accounted for a smaller proportion of all hospitalizations (Table 1).

**Table 1.**
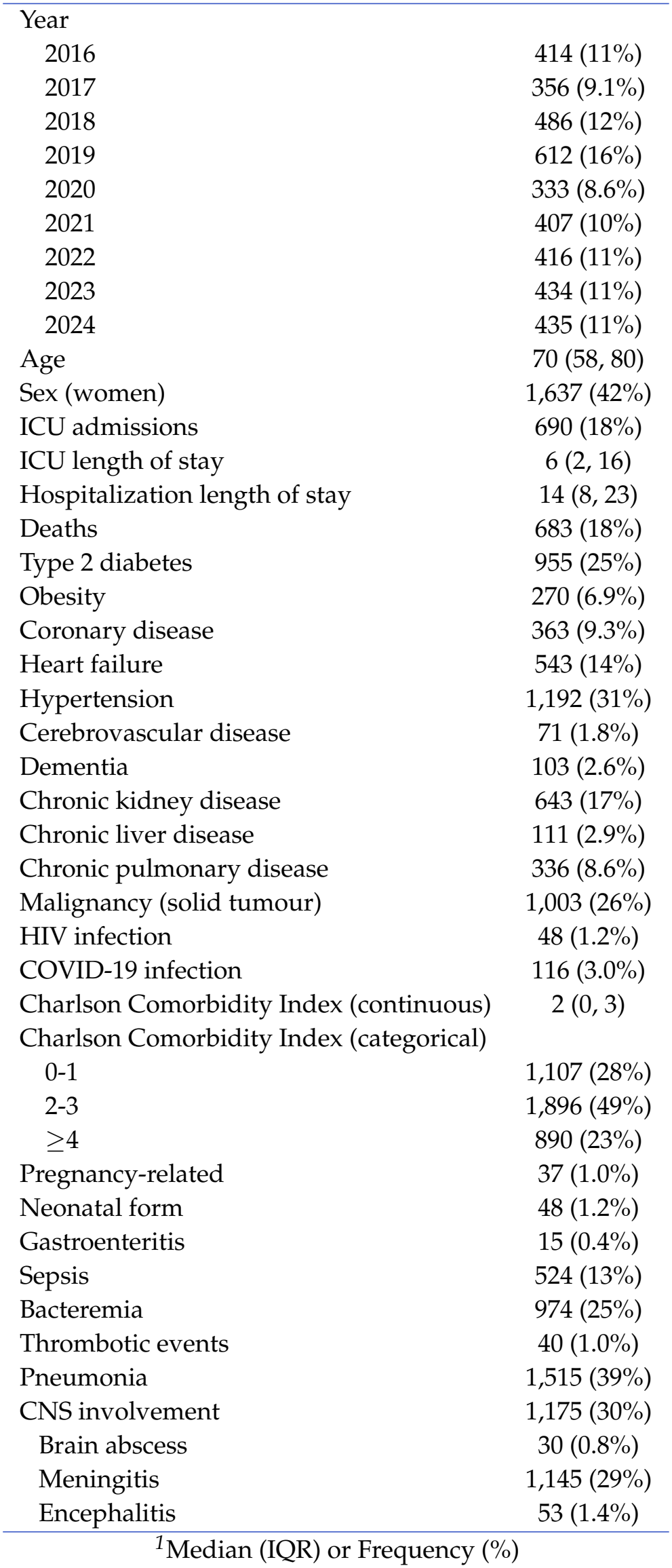
Overall characteristics of patients with listeriosis in Spain (2016–2024)

|  |  |
|---|---|
| Year |  |
| 2016 | 414 (11%) |
| 2017 | 356 (9.1%) |
| 2018 | 486 (12%) |
| 2019 | 612 (16%) |
| 2020 | 333 (8.6%) |
| 2021 | 407 (10%) |
| 2022 | 416 (11%) |
| 2023 | 434 (11%) |
| 2024 | 435 (11%) |
| Age | 70 (58, 80) |
| Sex (women) | 1,637 (42%) |
| ICU admissions | 690 (18%) |
| ICU length of stay | 6 (2, 16) |
| Hospitalization length of stay | 14 (8, 23) |
| Deaths | 683 (18%) |
| Type 2 diabetes | 955 (25%) |
| Obesity | 270 (6.9%) |
| Coronary disease | 363 (9.3%) |
| Heart failure | 543 (14%) |
| Hypertension | 1,192 (31%) |
| Cerebrovascular disease | 71 (1.8%) |
| Dementia | 103 (2.6%) |
| Chronic kidney disease | 643 (17%) |
| Chronic liver disease | 111 (2.9%) |
| Chronic pulmonary disease | 336 (8.6%) |
| Malignancy (solid tumour) | 1,003 (26%) |
| HIV infection | 48 (1.2%) |
| COVID-19 infection | 116 (3.0%) |
| Charlson Comorbidity Index (continuous) | 2 (0, 3) |
| Charlson Comorbidity Index (categorical) |  |
| 0-1 | 1,107 (28%) |
| 2-3 | 1,896 (49%) |
| ≥4 | 890 (23%) |
| Pregnancy-related | 37 (1.0%) |
| Neonatal form | 48 (1.2%) |
| Gastroenteritis | 15 (0.4%) |
| Sepsis | 524 (13%) |
| Bacteremia | 974 (25%) |
| Thrombotic events | 40 (1.0%) |
| Pneumonia | 1,515 (39%) |
| CNS involvement | 1,175 (30%) |
| Brain abscess | 30 (0.8%) |
| Meningitis | 1,145 (29%) |
| Encephalitis | 53 (1.4%) |

<sup>*1*</sup>Median (IQR) or Frequency (%)

Hospitalization rates showed a marked age gradient. The highest rates were consistently observed among people aged 75 years or older, followed by those aged 65–74 years. By contrast, rates were considerably lower among patients aged 1–14 and 15–44 years. Relatively high rates were also recorded among infants younger than one year, although with greater year-to-year variability (Figure 3).

**Fig. 3.**
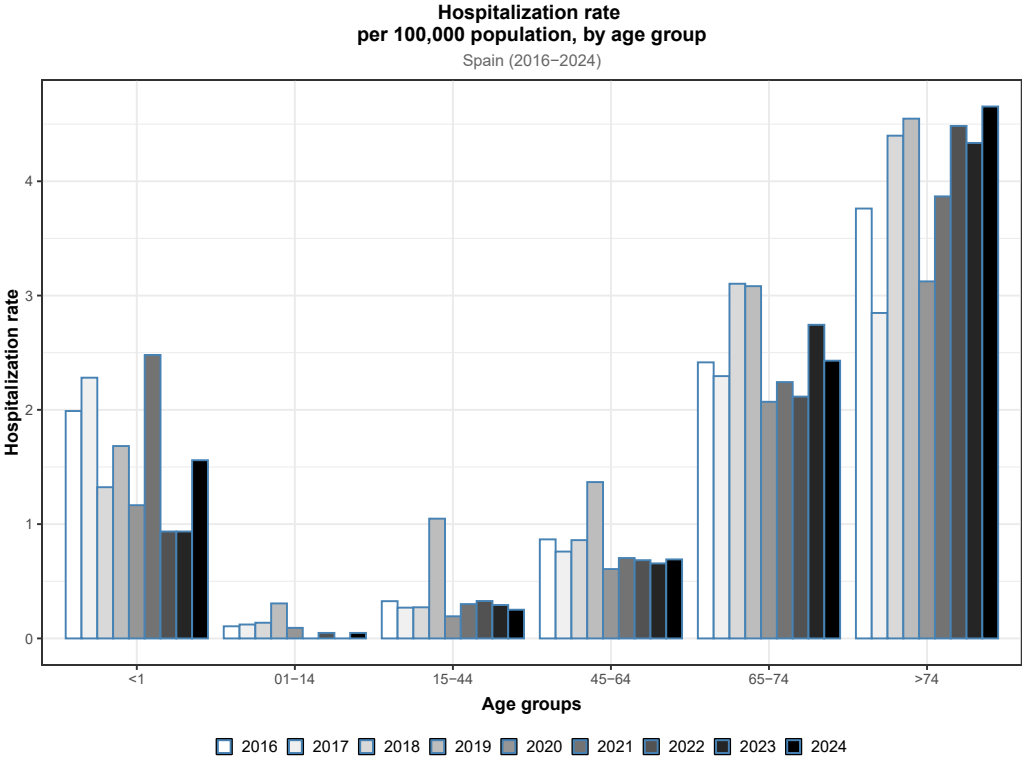
Hospitalization rates by age group.

**Fig. 4.**
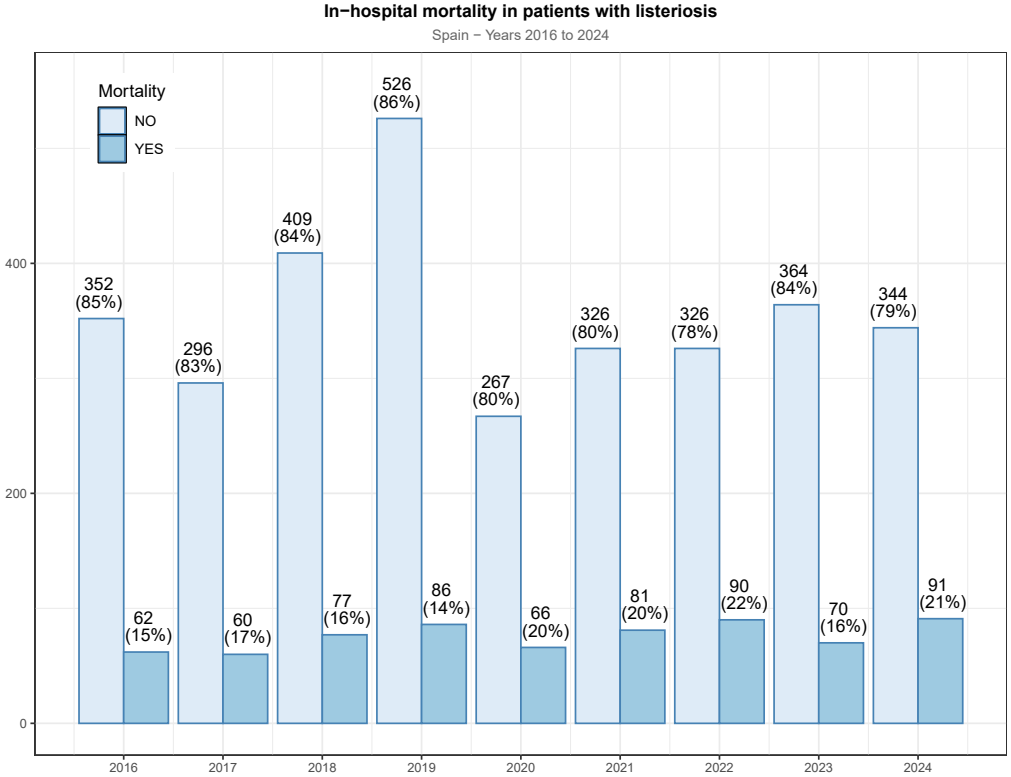
In-hospital mortality among patients with listeriosis.

During hospitalization, 683 patients died, corresponding to an overall in-hospital mortality rate of 18%. Annual mortality ranged from 14% to 22%. The lowest percentage of deaths was recorded in 2019, with 86 deaths among 612 hospitalizations (14%), whereas the highest was observed in 2022, with 90 deaths among 416 admissions (22%). In the last two years of the series, mortality was 16% in 2023 and 21% in 2024 (Figure 5).

**Fig. 5.**
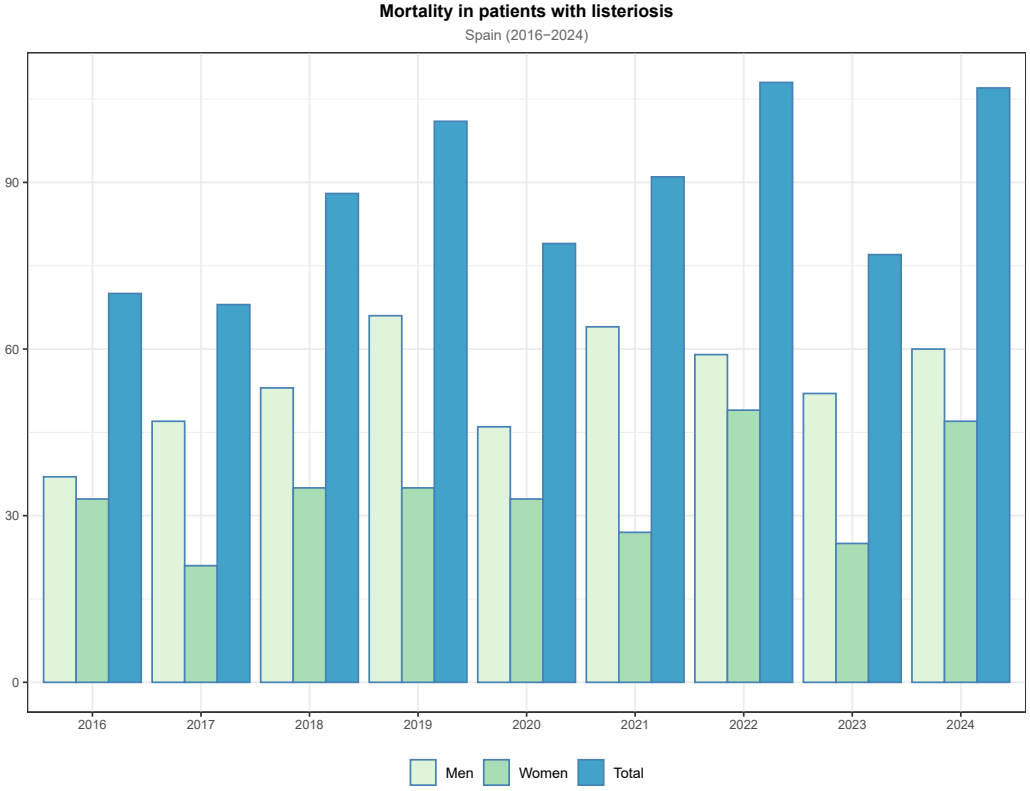
In-hospital mortality by sex.

The absolute number of deaths was higher among men than among women in every year of the study. Annual mortality varied in both sexes. The annual distribution of deaths by sex showed the highest absolute counts in 2019, 2022, and 2024 (Figure 5).

## 4. DISCUSSION

In this nationwide study of 3,893 patients hospitalized with *Listeria monocytogenes* infection in Spain between 2016 and 2024, we identified a substantial hospital burden, concentrated mainly among older adults, with a high prevalence of comorbidities and an in-hospital mortality rate of 18%. The series showed considerable temporal variation, with a peak of 612 patients in 2019, a sharp decline in 2020, and subsequent stabilization at approximately 400–435 hospitalized patients per year. We also observed substantial geographical differences in both the absolute number of patients and population-based hospitalization rates, a marked age gradient in hospitalization rates, and a high frequency of invasive manifestations, including bacteremia, sepsis, and central nervous system involvement. Overall, these findings show that listeriosis remains an uncommon infection but is associated with a substantial hospital burden and high mortality among patients requiring admission [1, 2, 9].

The peak in hospitalizations recorded in 2019 coincided with the major listeriosis outbreak in Andalusia, which was linked to the consumption of contaminated stuffed pork. This outbreak resulted in 207 confirmed cases and 141 hospitalizations, in addition to 3,059 probable cases [10]. However, the increase observed in 2019 should not be interpreted as being attributable exclusively to this outbreak. Previous studies based on Spanish hospital records had already described an upward trend in listeriosis hospitalizations between 1997 and 2015, and a subsequent national analysis documented a significant increase in admissions and mortality due to *L. monocytogenes* between 2000 and 2021 [8, 9]. Likewise, the national analysis published in 2026, which combined surveillance cases and hospital discharges for 2013–2022, also identified 2019 as the year with the highest number of individual cases and hospital discharges [13]. Thus, the increase in 2019 should be interpreted in the context of a pre-existing epidemiological trend, to which the Andalusian outbreak probably contributed substantially [8–10].

The temporal pattern observed should also be interpreted in the European context. In 2024, 3,041 confirmed cases of invasive listeriosis were reported in the European Union, corresponding to a rate of 0.69 cases per 100,000 population and 301 deaths; 81.7% of these deaths occurred in people aged over 65 years. Listeriosis remained the zoonosis with the highest proportion of hospitalizations and the highest case-fatality rate among reported zoonotic diseases [7]. These data support the continued importance of the disease and the particular vulnerability of older adults.

Nevertheless, a distinction must be made between population incidence reported by surveillance systems and the hospitalized patients included in our study. Although both indicators reflect related dimensions of the disease burden, they are not directly equivalent and do not allow us to conclude that the increase in hospitalizations observed necessarily represents a proportional increase in population incidence. This distinction is particularly relevant because the most recent national study by Carbajo et al. showed that surveillance records and hospital discharge data can yield different estimates: between 2013 and 2022, 3,597 individual cases and 4,466 hospital discharges were recorded, with case-fatality rates of 18.44% and 16.07%, respectively [13]. Our findings should therefore be interpreted as a description of the hospital burden of the disease rather than as a direct estimate of its population incidence.

The temporal pattern probably reflects the interaction of demographic, epidemiological, and healthcare-related factors. Population ageing and the increasing prevalence of chronic diseases may contribute to an expanding population susceptible to invasive listeriosis. In addition, the persistence of *L. monocytogenes* in the environment and food chain facilitates sporadic cases and outbreaks [2, 5, 15]. However, our study design does not allow us to identify the factors underlying the observed trend or quantify their respective contributions.

The decline to 333 hospitalized patients in 2020 should be interpreted cautiously. The COVID-19 pandemic may have affected both the incidence of listeriosis and the likelihood that cases were detected and led to hospitalization through several mechanisms, including changes in food consumption and handling practices, mobility restrictions, reduced or delayed healthcare access, hospital reorganization, and changes in the diagnosis, coding, or reporting of conditions unrelated to SARS-CoV-2. The available data do not allow us to determine whether this decline represented a true decrease in incidence or a transient change in case detection and recording. Indeed, a decline in listeriosis hospitalizations during 2020 was also described in the national analysis by Vázquez et al., supporting the existence of a temporal phenomenon coinciding with the pandemic, although its mechanism cannot be established [9]. The sustained recovery in hospitalizations from 2021 onward suggests that the 2020 decline did not necessarily reflect a structural reduction in the disease burden.

The geographical distribution showed substantial heterogeneity. Andalusia and Catalonia accounted for the largest absolute numbers of hospitalizations, which was partly expected given their large populations and, in the case of Andalusia, the impact of the 2019 outbreak. However, population-based hospitalization rates were higher in Galicia, Andalusia, Madrid, and Aragon. This discrepancy between absolute burden and population-based rates indicates that the geographical distribution of listeriosis-related hospitalization cannot be explained solely by population size. Previous Spanish studies have also identified geographical variability in the burden of listeriosis, with high rates in several communities in northern and north-eastern Spain [8, 11, 13]. Clusters and outbreaks associated with specific genetic variants have also been described in northern Spain, highlighting the possible contribution of local epidemiological events to geographical heterogeneity [11, 12].

These geographical differences should be interpreted cautiously, as they may reflect both true differences in exposure and differences in demographic structure, comorbidity prevalence, diagnostic practices, and clinical coding. Because individual-level information on food exposure, epidemiological links to outbreaks, and genomic characterization of isolates was unavailable, we cannot attribute the higher rates observed in certain autonomous communities to a specific cause.

The marked age gradient in hospitalization rates is one of the most consistent findings of this study. The highest rates occurred among people aged over 74 years, followed by those aged 65–74 years. This pattern is consistent with Spanish and European studies showing that invasive disease and mortality are concentrated among older adults [4, 8, 15]. Older age should also be considered in the context of the high prevalence of comorbidities and immunosuppression in this population, which may promote progression to invasive disease [2, 4].

The high comorbidity burden observed is consistent with this susceptibility profile. Hypertension, type 2 diabetes mellitus, solid malignancies, chronic kidney disease, and heart failure were common, and nearly three-quarters of hospitalized patients had a Charlson score of at least 2. Although the descriptive design does not allow causal relationships to be established or adjusted risks to be estimated, these conditions constitute a profile of clinical vulnerability consistent with that described in cohorts of invasive listeriosis. In a previous national analysis based on administrative hospital data, age, sepsis, and malignancy were the variables most strongly associated with mortality, while chronic kidney disease, immunosuppression, and central nervous system involvement were also associated with mortality in the multivariable model [16]. In the multicentre study from Granada, age, diabetes mellitus, chronic kidney disease, liver disease, and cancer were associated with early mortality following severe listeriosis [17].

These findings are consistent with those of the prospective MONALISA cohort, in which older age and certain underlying conditions, particularly active cancer and organ dysfunction, were associated with a poorer prognosis [4]. However, differences between a clinical cohort with microbiological confirmation and an administrative hospital database limit direct comparisons.

The clinical presentation in our hospital series was dominated by invasive forms of disease. Bacteremia was recorded in one-quarter of admissions, sepsis in 13%, and central nervous system involvement in 30%, predominantly as meningitis. These findings are consistent with the ability of *L. monocytogenes* to cause invasive infection in vulnerable patients, including central nervous system disease [2–4]. In a Spanish hospital series of 41 patients with microbiologically confirmed infection, neuroinvasive forms were present in 41.5% of cases and were associated with severe disease, although not with mortality [18].

The frequency of these manifestations should be interpreted in light of the fact that our population consisted exclusively of hospitalized patients and therefore represents a more severe disease spectrum than *L. monocytogenes* infection in the general population. Comparisons with clinical cohorts of invasive listeriosis, such as MONALISA, help contextualize these findings, although differences in inclusion criteria and definitions of clinical manifestations may explain some of the variability between studies [3, 4].

Differences between the frequency of neurological involvement observed in this series and that reported in other studies should be assessed in light of the different definitions and data sources used. In a previous national analysis also based on the minimum basic hospital discharge dataset, neurological involvement was identified in 44.7% of hospitalized patients, and meningitis accounted for 90.4% of cases with neurological involvement [19]. Hospital discharge records allow large populations to be analyzed and national trends to be described, but they rely on diagnostic codes and do not allow microbiological confirmation of the diagnosis, precise differentiation between meningitis, meningoencephalitis, and encephalitis, or determination of the temporal sequence of clinical manifestations. This limitation also affects interpretation of pneumonia, which was identified in 39% of admissions. The available data do not establish that pneumonia was caused by *L. monocytogenes*, as it could have represented a coinfection, aspiration pneumonia, a complication arising during hospitalization, or a concomitant diagnosis coded during the admission.

The low proportion of pregnancy-related and neonatal cases warrants specific consideration. In this cohort, obstetric and neonatal episodes accounted for 1.0% and 1.2% of the total, respectively. This distribution contrasts with that reported in some previous national series and may reflect differences in the periods studied, data sources, and criteria used to identify and code maternal and neonatal episodes. However, our data do not allow us to determine which of these factors explains the observed distribution. The comparison with the national series covering 1997–2015 is particularly notable, as pregnancy-related and neonatal hospitalizations accounted for 7% and 4%, respectively, in that study [8]. This difference should not be interpreted as evidence of a true reduction in pregnancy-associated listeriosis without considering the methodological differences between studies. Listeriosis associated with pregnancy remains particularly important because of its fetal and neonatal consequences, even though it represents a small fraction of total hospitalizations [2, 4, 8].

The overall in-hospital mortality rate of 18% highlights the severity of listeriosis among patients requiring admission. This figure is similar to that reported in other Spanish studies based on hospital records. Herrador et al. reported a mortality rate of 17% among hospitalizations from 1997 to 2015, Garcia-Carretero et al. reported a mortality rate of 16.8% between 2001 and 2016, and Carbajo et al. observed a case-fatality rate of 16.07% among hospital discharges between 2013 and 2022 [8, 13, 16]. Direct comparisons of mortality rates across studies should be made cautiously because of differences in populations, case definitions, healthcare settings, and study periods.

The annual variation in mortality, ranging from 14% in 2019 to 22% in 2022, requires cautious interpretation. The lower proportional mortality in 2019, despite the highest absolute number of hospitalizations, may reflect differences in the characteristics and severity of hospitalized cases during that year. However, this explanation is necessarily speculative, as individual-level information was unavailable on links to outbreaks, severity at admission, antibiotic treatment, appropriateness of therapy, diagnostic delay, immunosuppression, or specific causes of death. Similarly, the higher mortality percentages observed in 2022 and 2024 do not, by themselves, allow us to infer changes in strain virulence, treatment effectiveness, or quality of care.

The absolute number of deaths was higher among men in every study year. This finding should be interpreted in the context of the predominance of men in the hospitalized cohort and does not establish that male sex is an independent prognostic factor. The national analysis by Carbajo et al. identified an independent association between male sex and mortality among hospital discharges (adjusted OR, 2.78), although methodological differences preclude direct extrapolation of this result to our cohort [13]. Because our study did not include a specific multivariable analysis, we cannot determine whether the higher absolute mortality observed among men reflects differences in the composition of the hospitalized population or an independent effect of sex.

From a clinical perspective, these results support considering listeriosis in older, immunocompromised, or substantially comorbid patients presenting with bacteremia, sepsis, or signs of central nervous system involvement. However, because treatments, antimicrobial appropriateness, and time to treatment initiation were not assessed, the impact of healthcare strategies on the observed mortality cannot be established.

From a prevention perspective, the findings reinforce the value of targeting interventions toward groups at highest risk: older adults, patients with malignancy, diabetes, chronic kidney disease, liver disease, or immunosuppression, and pregnant women. Prevention should not be limited to individual recommendations; it requires sustained control of *L. monocytogenes* throughout the food chain, surveillance of ready-to-eat foods, prompt investigation of case clusters, and effective traceability of contamination sources. The Andalusian outbreak illustrates how a single contaminated product can generate a considerable clinical burden and underscores the importance of a coordinated response involving healthcare services, microbiology, public health, the food industry, and food safety authorities [10, 15].

Integrating clinical and epidemiological surveillance with microbiological characterization and food traceability, including whole-genome sequencing, may facilitate the identification of clusters and common sources of contamination. This approach, consistent with the One Health framework, is particularly relevant for a pathogen whose transmission depends on the interaction between the food chain and host susceptibility [15, 20].

This study has several strengths. It includes a large, contemporary national series, covers nine years, and encompasses the 2019 outbreak, the COVID-19 pandemic, and the subsequent years. The availability of information on age, sex, comorbidities, clinical manifestations, ICU admission, length of hospital stay, and mortality provides a broad overview of the clinical presentation and outcomes of hospitalized patients. In addition, extending the study period through 2024 makes it possible to describe trends after 2022.

Nevertheless, several important limitations should be acknowledged. First, the study includes only hospitalized patients and therefore does not estimate the overall incidence of listeriosis in the population or adequately represent mild, gastrointestinal, or outpatient-managed cases. Second, the use of administrative diagnostic codes may be subject to misclassification, variability in clinical recording, and changes in coding practices across hospitals or over time. Third, the database does not allow microbiological confirmation of each episode, identification of serogroups, lineages, or genomic sequences, determination of the food source, establishment of links to an outbreak, or analysis of antimicrobial susceptibility.

Furthermore, we could not assess clinical variables that are important determinants of prognosis, such as baseline functional status, pharmacological immunosuppression, physiological severity at admission, laboratory findings, diagnostic delay, antimicrobial treatment, microbiological focus, or the immediate cause of death. Therefore, the observed findings should be interpreted as descriptions of the hospital burden rather than as causal relationships. Finally, comparisons with epidemiological surveillance systems should be made cautiously, since hospital records and public health surveillance differ in case definitions, coverage, denominators, and purpose.

Overall, this study extends the characterization of patients hospitalized with listeriosis in Spain through 2024 and demonstrates high in-hospital mortality, a marked age gradient, and a heterogeneous geographical distribution. Interpretation of temporal and geographical trends requires integration of hospital records with epidemiological and microbiological surveillance systems, because administrative data alone cannot distinguish changes in population incidence from variations in detection, coding, or the size of the susceptible population.

## Data Availability

All data are available on reasonable request at https://www.sanidad.gob.es/estadEstudios/estadisticas/sisInfSanSNS/aplicacionesConsulta/home.htm.

## STATEMENTS AND DECLARATIONS

### Authors’ contributions

Dr. Coronado-Fernandez conceived and designed the study, wrote the first draft of the manuscript. Rafael Garcia-Carretero preprocessed and analysed the data. Dr. Mendo-Pedrajas, Dr. Rondon-Fernandez, Dr. Valle-Borrego and and Dr. Peiro-Villalba critically reviewed and edited the final draft of the manuscript. Dr. Garcia-Carretero supervised the project. All authors read and approved the final manuscript.

### Availability of data and materials

The datasets generated during and/or analysed during the current study are not publicly available because a contract signed with the Spanish National Health System, which provided the data set, prohibits the authors from providing their data to any other researcher. Furthermore, the authors must destroy the database upon the conclusion of their investigation. The database cannot be uploaded to any public repository. However, they are are available on reasonable request at Health Information System - Consult applications.

### Consent for publication

Not applicable

### Funding

The authors received no financial support for the research, authorship, and/or publication of this article.

### Competing interests

The authors have no conflicts of interest to declare.

## Notes

### Competing Interest Statement

The authors have declared no competing interest.

### Author Declarations

The datasets generated during and/or analysed during the current study are not publicly available because a contract signed with the Spanish National Health System, which provided the data set, prohibits the authors from providing their data to any other researcher. Furthermore, the authors must destroy the database upon the conclusion of their investigation. The database cannot be uploaded to any public repository. However, they are are available on reasonable request at https://www.sanidad.gob.es/estadEstudios/estadisticas/sisInfSanSNS/aplicacionesConsulta/home.htm.

